# The Clinical Needs of People with Myalgic Encephalomyelitis/ Chronic Fatigue Syndrome; Results of a Mixed Methods Survey

**DOI:** 10.64898/2026.12.17.26370752

**Authors:** Sarah F Tyson, Russell Fleming

## Abstract

**Objective:** To explore the clinical needs of people with Myalgic Encephalomyelitis/ Chronic Fatigue Syndrome (ME/CFS)

**Methods:** Adults diagnosed with ME/CFS in the UK were invited to complete the Clinical Needs Assessment for ME (CNAME) using an online survey. The CNAME comprises 34 statements regarding users’ needs (e.g. “I need mobility aids”) to which they agree or disagree. The needs encompass the service’s approach, understanding ME/CFS, and the care and support plan. There are also two free text questions regarding the services accommodation and “anything else they would like to tell us”.

**Results:** The 468 participants reported a high degree of need (mean =13 needs, sd 8.87, range = 5-48). Participants needed to be treated by knowledgeable professionals who understood ME/CFS is a physical, rather than psychological illness. They needed flexible long-term support, advocacy and practical help to address activity and participation limitations, self-management (including energy levels, activity limitations and fluctuations), active management of co-morbidities and symptoms, and support to address social isolation and interactions with other people.

**Conclusions:** People with ME/CFS need to be taken seriously by ME-informed professionals who provide flexible, joined up care including long-term support, advocacy and practical help to address symptoms, co-morbidities, and activity and participation limitations.

## Introduction

Myalgic encephalomyelitis (ME)/ chronic fatigue syndrome (CFS) is a chronic, multisystem condition of unknown cause, although recent genetic studies indicate a neuroimmune aetiology^1^. The main symptoms are debilitating fatigue/exhaustion, post-exertional malaise, cognitive impairments, sleep disturbances, pain and dysautonomia^2,3^, which are highly disabling. Up to 75% have limited work capacity, and 25% are severely affected leaving them house- or bed-bound^3–6^. Consequently, quality of life is often poor and lower than other disabling chronic conditions^7–8^. It is thought to affect 404,000 people of all ages in the UK^9^. This is likely an underestimate however, as some 45% of 1.9 million people in the UK with Long COVID are also believed to meet the diagnostic criteria for ME/CFS^10^.

Clinical management of ME/CFS is challenging. As the cause is unknown, there are no objective biomarkers to support diagnosis, nor curative or disease modifying treatments. Consequently, UK clinical guidelines^11^ recommend individualised multidisciplinary supportive care including thorough assessment to rule out alternative diagnoses and self-management approaches to manage symptoms, energy levels and fluctuations, and activity and participation limitations.

A key to providing individualised care is to understand the patient’s needs. Needs assessment identifies what matters to patients and supports shared decision-making about individualised care and support. Although a relatively new concept in the ME/CFS community, it is well established in other areas of health and social care: The UK Care Quality Commission lists assessing patients’ needs as a core competency for health care professionals and clinical services^12^.

As part of a project to develop a clinical assessment toolkit for ME/CFS, we co-produced the Clinical Needs Assessment for ME (CNAME) with people with ME/CFS and professionals in specialist ME/CFS services^13^. The CNAME is a mixed-methods checklist which produces a profile of the patient’s needs to support care planning. However, at a population level, clinical needs can inform service benchmarking and service development. Here, we report the clinical needs of people with ME/CFS using data from CNAME development and validation study^13^.

## Method

UK Adults diagnosed with ME/CFS were recruited via publicity in ME Association’s social media and other publicity channels, ME/CFS support groups, and the 25% ME Group (a UK Charity for people with severe ME/CFS). They completed the CNAME via an online survey. The CNAME comprises 34 statements regarding users’ needs (e.g. “I need mobility aids”) to which the user agrees or disagrees. The needs encompass the service’s approach, understanding ME/CFS, and the care and support plan. The latter covers action planning, and managing symptoms, energy/activity, comorbidities, activities of daily living, mobility and occupation. Two open free text questions asked about what accommodations participants needed to engage with a service and “anything else they would like to tell us about their needs”. Analysis was simple descriptive statistics for the dichotomous questions, and thematic content analysis for the free text sections.

## Results

Of the 468 participants, 413 (88.1%) were women. The mean age was 54.28 years (sd 13.44, range 18-85) and the mean time since diagnosis was 15.84 years (sd 11.78, range 0.80-55). Most were moderately affected (n=233, 44.9%), followed by mild (n=145, 31.1%) and severe (n=89, 19%) ME/CFS. A high degree of need was revealed. The mean number of needs per person was 13 (sd 8.87, range = 5-48). Over 85% reported service-related needs, particularly, sufficient time to explain their situation and to ask questions and express concerns; information about ME/CFS, what to expect from the service and contact details; flexible appointments; and support beyond normal discharge (Table 1).

**Table 1.** People with ME/CFS’ identified needs regarding the ME/CFS service.

| I need: …… | N (%) answering ‘agree’ |
|---|---|
| To be able to ask questions, express doubts and concerns | 463 (98.9%) |
| Information about what to expect from the service including the treatment/ management approach | 462 (98.7%) |
| Time and support to explain my situation and the difficulties I am having | 457 (97.6%) |
| To know who to contact for advice and support, and how to contact them. | 450 (96.2%) |
| Appointments to be flexible to meet my needs | 450 (96.2%) |
| Follow up support after discharge to see how I am doing e.g. follow up / review appointments | 429 (92.9%) |
| Feedback and discussion about whether I am doing ‘the right thing’ | 411 (87.8%) |
| A check to see if I would like more information or to revisit discussions | 409 (87.4%) |
| Help to organise on-going support after discharge e.g. from GP or other services for monitoring, review of care and support plan etc | 401 (85.7%) |
| Information (e.g. leaflets, websites, webinars, or apps etc) in a format I can understand and use. | 401 (85.7%) |

Similarly, nearly all participants needed support to understand their illness (Table 2), including an explanation for the illness, its prognosis, and the impact of other health conditions. They also identified a need for support for families and carers, and help explaining ME/CFS and its impact to ‘officials’ such as employers, or non-specialist professionals. Two-thirds needed support to explain their illness to significant others and to involve them in their care, help connecting with others with ME/CFS, and reducing social isolation. Three-quarters needed help to build confidence to manage their illness, and help to manage co-morbidities and medications for symptom management.

**Table 2.** People with ME/CFS’ identified needs regarding ‘Understanding ME/CFS’.

| I need: …… | N (%) answering ‘agree’ |
|---|---|
| Discussion and advice about other health conditions which may interact with, and impact on my ME/CFS. This may involve referral to other services | 443 (95.9%) |
| Emotional and/or practical support for my family/carers | 437 (94.6%) |
| Information about the likely prognosis and possibility of recovery | 396 (85.7%) |
| An explanation for my illness, symptoms and disabilities | 391 (84.6%) |
| I need information and support to explain ME/CFS and my difficulties to ‘officials’ e.g. employers, other health care professionals | 387 (83.8%) |
| I need information about relevant ME/CFS support groups/ charities or other resources including advocacy support | 376 (80.3%) |
| I need support to build my confidence to manage my illness | 347 (74.1%) |
| I need information and support to explain ME/CFS and my difficulties to my family/ carers/significant others | 314 (68.0%) |
| I need information and support about medications e.g. symptom management or for other conditions that impact on my ME/CFS. NB. This may include referral or signposting to other services | 285(62.6%) |
| I need support to involve my family/ carers/significant others in my care | 278 (60.2%) |
| I need advice and support about keeping in touch with friends/ family, managing/maintain relationships. or breaking out of social isolation | 273 (58.3%) |
| I need opportunity to ‘meet’ others with ME/CFS. This maybe in person, remotely or virtual | 260 (55.6%) |

Care and support planning needs were slightly less common (Table 3). Nearly all participants needed help managing activity limitations and fluctuations. About three-quarters needed support with symptom management, basic activities of daily living, work or education, benefits and social care. Approximately two-thirds needed help identifying needs, priorities and goals, developing an action plan and managing mobility. Needs regarding family life, domestic care, socialising and communication were least common, affecting 43–48% of participants.

**Table 3.**
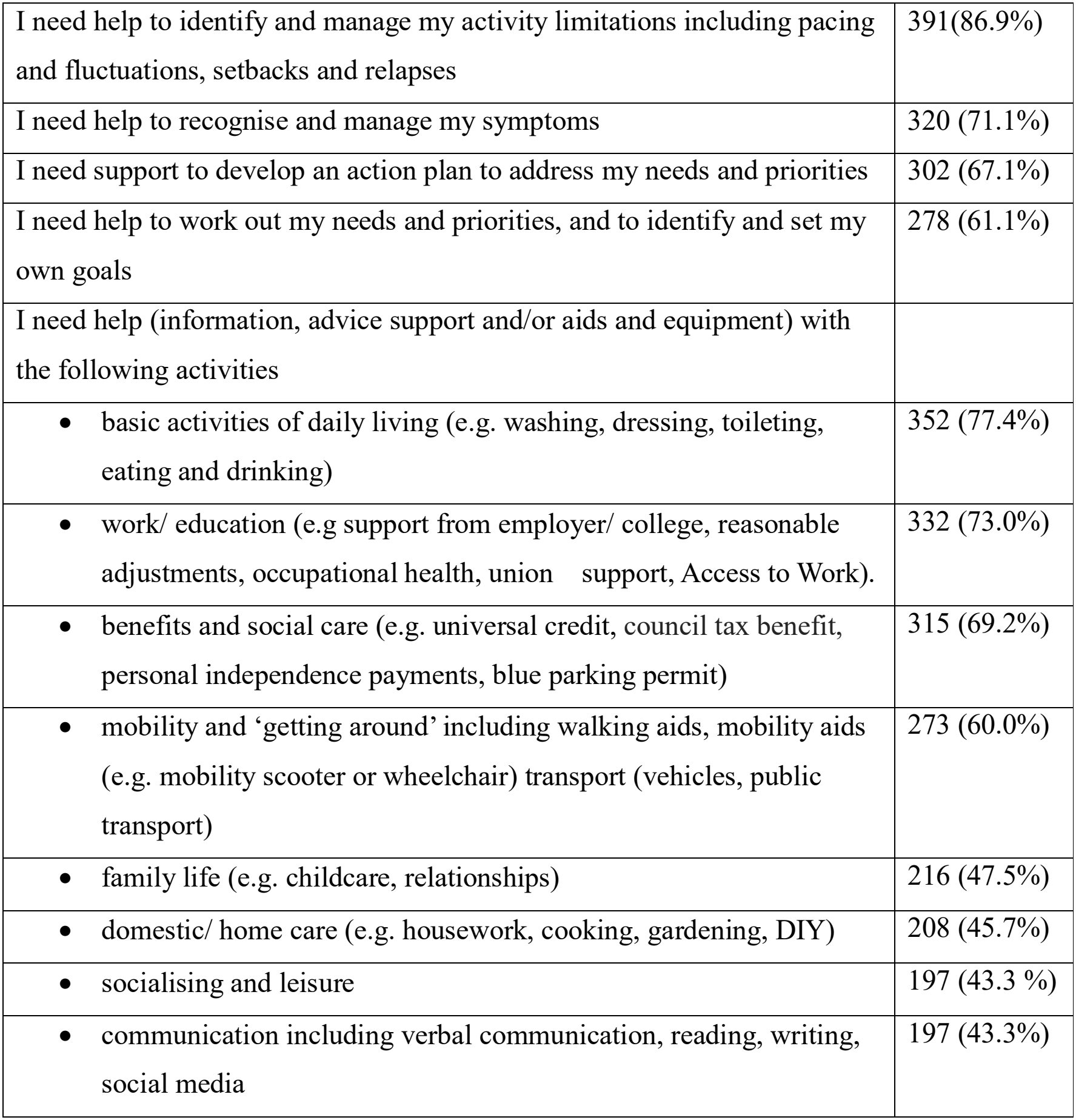
People with ME/CFS’ identified needs regarding ‘developing a care and support plan’.

|  |  |
|---|---|
| I need help to identify and manage my activity limitations including pacing and fluctuations, setbacks and relapses | 391(86.9%) |
| I need help to recognise and manage my symptoms | 320 (71.1%) |
| I need support to develop an action plan to address my needs and priorities | 302 (67.1%) |
| I need help to work out my needs and priorities, and to identify and set my own goals | 278 (61.1%) |
| I need help (information, advice support and/or aids and equipment) with the following activities |  |
| • basic activities of daily living (e.g. washing, dressing, toileting, eating and drinking) | 352 (77.4%) |
| • work/ education (e.g support from employer/ college, reasonable adjustments, occupational health, union support, Access to Work). | 332 (73.0%) |
| • benefits and social care (e.g. universal credit, council tax benefit, personal independence payments, blue parking permit) | 315 (69.2%) |
| • mobility and ‘getting around’ including walking aids, mobility aids (e.g. mobility scooter or wheelchair) transport (vehicles, public transport) | 273 (60.0%) |
| • family life (e.g. childcare, relationships) | 216 (47.5%) |
| • domestic/ home care (e.g. housework, cooking, gardening, DIY) | 208 (45.7%) |
| • socialising and leisure | 197 (43.3 %) |
| • communication including verbal communication, reading, writing, social media | 197 (43.3%) |

The qualitative analysis of participants’ comments and feedback supported and extended the quantitative findings. It is notable that although the survey focussed on needs for specialist ME/CFS services, many participants commented on healthcare more broadly, and some discussed social care and health and disability benefits. We refer therefore to ‘professionals’ and ‘services’, rather than specifically to specialist ME/CFS services. Two overarching themes emerged; ‘Being Taken Seriously’, and ‘Joined Up Care’.

### Being Taken Seriously

Above all, participants needed professionals who understood ME/CFS and recognised it was a serious disabling physical illness, rather than psychological condition, or the consequence of deconditioning. Participants often described this as *“being ME-informed”* and wanted *“to be taken seriously”;* be listened to, believed, and respected. This was needed to validate participants’ experience and build confidence and trust.

> *“One big need is to know that I am going to be seen by a sympathetic dr who believes in a physical biomedical cause of ME & listens to what patients say*.*” (PTID177) “By far the most significant issue is the lack of understanding of other people, more specifically those in the medical professions,” (PTID309)*
>
> *“The general support I receive is very poor. GP does not seem interested in my health and as such, doesn’t want to see me or give any support*.*” (PTID215)*

Participants expressed concern about discussing the emotional and social impact of ME/CFS fearing they would be ascribed to a psychological cause, which could lead to inappropriate or harmful care, such as graded exercise/activity therapy or cognitive behavioural therapy. Importantly, participants highlighted that they were not rejecting psychological support; they were asking for it. Rather, they needed support for the emotional consequences of ME/CFS to sit alongside, rather than replace the physical illness.

> *“The loneliness, uncertainty and fear involved in ME/CFS is a massive thing… There is still a stigma attached to the condition, even though the NHS pay lip service to acceptance of it.... The psychological effects of this attitude CANNOT be underestimated - it adds a tremendous burden*.*” (PTID370)*
>
> *“I’m cautious about discussing mental health in relation to M*.*E because I don’t want it to be written off as hysteria or psychosomatic*.*” (PTID70)*
>
> *“I need mostly to know I can trust [professionals] to understand the vulnerability of the condition and the damage that gaslighting and psychologisation can do*.*” (PTID85)*

### Joined Up Care

Participants described how their care often involved navigating multiple services, agencies and professionals which was physically and cognitively exhausting. They wanted *“joined up care”*: a named professional who knew their history, took responsibility for coordinated care and advocated for them, so they did not have to repeat their story or navigate complex care systems themselves. They asked for practical help, *“not just information and signposting about where to find it”*. This included communicating and sharing information within and between services, chasing up services, helping with forms, calls and letters, attending appointments with them, and helping them navigate referrals, other services, and to access everyday support, benefits and social care.

> *“The physical and emotional cost of reaching out for help is so large that the help received needs to be high quality and timely. I don’t have the energy to keep re-explaining my situation and symptoms, so …. only having to deal with one or two people who are familiar with me and my individual circumstances is important. At the moment, all the “heavy lifting” of seeking and accessing health care is on the person who has the least resources and is the least capable (the patient)*.*” PTID441*
>
> *“The main issue has been a lack of practical help accessing services. Sometimes you need someone to sit and talk you through a form or make a phone call on your behalf and there is a gap in advocacy for people who are limited and who struggle with this*.*” (PTID239)*

The timescale of support was also an important issue. Many participants described being discharged after initial support and “*left to self-manage*”. They struggled to access further help when their condition fluctuated or circumstances changed. They needed regular reviews and an easy route to re-access services. Participants compared their experience unfavourably with services for other long-term conditions, such as multiple sclerosis or Parkinson’s Disease. These provided long-term support, often by a specialist nurse and were considered a model that could be adopted for ME/CFS.

> *“I think most important to me is follow up care*… *[I was] discharged from ME service and just left to get on with it*.*” PTID42*
>
> *“[Needs] fluctuate; I had lots of support when I was diagnosed …. but now I am worse again it’s hard to know when to turn or get further support*.*” PTID258*

However, participants had little confidence that such support was available. Many felt services were limited to pacing and psychological approaches, which did not encompass all their needs. Several participants called for services to become ‘*NICE compliant*’, by which they meant that services should implement the 2021 NICE Guidance for ME/CFS^11^. They highlighted that this involved medical intervention to manage symptoms and co-morbidities, and interventions to address activity and participation limitations, which were lacking in current services.

### Individualised Care

The second free-text survey question asked about the accommodations participants needed to be able to attend a service. Participants described services as rigid and unhelpful in the way they operated. Participants felt that, as patients, they were expected to fit in with services’ systems and processes, which were designed around the service’s needs rather than the patients. The demands of attending the service often exceeded participants’ capabilities which prevented access. Three themes emerged regarding the accommodations needed to enable them to attend; flexibility, providing information and minimising demands. These are summarised below and Supplementary File 1 provides more detailed recommendations.

## 1. Flexibility

The overarching need was for flexibility, allowing patients to choose the format that suited them best. Participants stressed that flexibility should extend across the care pathway, from booking and reception to consultations.

> *“I need people to understand I can only do limited amounts at one time, so driving to an appt and then fitting in with their timetable, including long waits, etc, is debilitating. Receptionists … need to understand this too, not only the practitioners*.*” (PTID336)*

The two main aspects of flexibility raised were regarding attending in-person and scheduling appointments.

### 1.1 Alternatives to attending in-person

Many participants reported they would be unable to attend in-person and needed ‘remote’ alternatives such as telephone, video or online appointments. However, not everyone had access to technology, and it could be challenging for the more severely affected. Thus, home visits, or communication via email or messaging would sometimes be needed instead.

### 1.2 Flexible scheduling

As ME/CFS fluctuates, participants could not always predict whether they would be able to attend or engage with an appointment. Therefore, services needed to recognise appointments may need to be cancelled or rescheduled at short notice.

Many worried this could lead to penalties, discharge or being labelled *‘difficult’* or *‘non-compliant’*. They wanted services to make it clear that short-notice changes were accepted without judgement. Flexible timing of appointments, with both morning and afternoon appointments and flexible appointment lengths were also needed. Some participants could only tolerate a short appointment, while others needed longer to provide information, process information and formulate answers.

## 2. Provide Information

Participants explained how they needed clear information to manage the challenges of engaging with services, particularly when attending in-person. They needed to know what appointments would involve, how long they would last, what facilities were available, and what travel and mobility demands to expect.

## 3. Minimising the demands of attending appointments

Participants highlighted the cumulative demands of preparing, travelling, waiting, etc and that they needed to conserve energy for the appointment itself.

### 3.1 Cognitive demands and communication

Respondents described difficulty answering unexpected questions, processing information, or remembering advice. Thus, they asked for written and online resources in advance; extra time to process information and answer without being rushed or interrupted, appointment reminders, and few last-minute changes.

### 3.2 Travel and mobility

Participants consistently raised how travel and navigating unfamiliar environments was physically and cognitively demanding. Alongside remote appointments, participants called for accessible premises and clear information about what getting there would involve, and what assistance or equipment was available.

### 3.3 The environment

For some participants, the environment made in-person attendance challenging or impossible. Common requests included a quiet place to rest, preferably with reclining seats or beds for those with orthostatic intolerance, and reduced sensory stimulation, including light, noise and fragrances.

## Discussion

The results of this study show that people with ME/CFS need knowledgeable, understanding ‘ME-Informed’ clinicians who take them seriously and provide joined up, individualised care. Joined up care meant long-term support, practical help and advocacy with a clear route back into services when needed. To make services accessible, people with ME/CFS needed alternatives to in-person appointments, flexible scheduling, information in advance, and adjustments for cognitive and communication difficulties, mobility limitations and sensory sensitivities. When it came to the content of care provided, most participants reported they needed help to manage their energy and activity levels (including pacing), and to understand their condition. This encompassed prognosis, co-morbidities, symptom management, support for carers, tackling social isolation, and explaining their ME/CFS to others. Practical help was needed to manage the personal and extended activities of daily living, work and education, welfare benefits and social care. Notably, there was a strong overlap between the needs expressed in this paper and the recommendations in the 2021 NICE Guidelines for ME/CFS^11^.

Many qualitative studies have examined people’s needs previously. Most recently, these were summarised in a meta-synthesis of 47 qualitative papers published in 2020, which used a meta-ethnography approach to explore people with ME/CFS’s preferences for service-related and informal support^14^. Like the current study, it highlighted people with ME/CFS’ need to be taken seriously by professionals who recognise ME/CFS as a physical illness and who provide flexible, long-term individualised care. Both studies also identified unmet needs for practical support and advocacy and noted less favourable provision than for other long-term disabling conditions. The current study builds on this by adding quantitative data to further illustrate those needs, and specific suggestions regarding the service changes required to meet those needs.

Two large recent surveys of people with ME/CFS’ experience of their illness, including health care (but not specifically specialist ME/CFS services) found high degrees of dissatisfaction, and unmet needs^15,16^. Respondents highlighted lack of access to care as a primary concern. This was because many areas of the UK have no commissioned specialist ME/CFS services and because the practical problems identified in the current study meant that existing services were considered inaccessible for some people with ME/CFS. Other issues included time-limited specialist care without ongoing support^15,16^; negative interactions with uninformed or unsympathetic professionals^15^, and lack of vocational rehabilitation and social care^15^. However, it should be noted that most respondents had lived with ME/CFS for many years, so it is not clear whether their experiences were contemporary.

There is limited information about the composition or performance of UK specialist ME/CFS services which makes it difficult to determine whether they meet the needs identified here. A 2023 survey by the British Association of Clinicians in ME/CFS (BACME)^17^ highlighted the variability in the way services are configured and operate. However, over 70% of responding services reported they offered remote assessments and appointments, which they felt had increased access to care for the severely affected since the Covid pandemic. Most reported they offered a flexible number and type of appointments according to individuals’ need. Most teams’ skill mix was often inadequate to meet the needs participants identified in the current study. For example, only 43% of teams had access to medical input, while social work input was recorded as ‘other’. To address resource limitations, most teams ‘signposted’ or referred to other services and liaised with education providers and/or employers. However, it is unlikely this provided the practical help and advocacy our participants sought. It is noteworthy that this BACME survey^17^ did not include any questions regarding social care, or provision of aids and equipment to ease disability, provision of support to carers, or about social isolation, or environmental adaptation suggesting these issues were not a priority.

The BACME survey^17^ reported that nearly all responding services that they followed the 2021 NICE Guidelines^11^ and rejected the psychosomatic model of ME/CFS (variously referred to as deconditioning or ‘unhelpful illness beliefs’). Most offered some form of education programme and psychological therapy. The psychological therapy was intended to help patients cope with the impact of ME/CFS rather cure perceived dysfunctional illness beliefs. Similarly, nearly all respondents reported their service rejected the use of fixed increments to increase activity (referred to as graded exercise therapy), preferring an individualised, patient-led approach to activity management and energy conservation. Thus, there is some indication, from this self-reported survey, that most UK specialist ME/CFS services address the needs identified in the current paper, at least to some extent. Most rejected a psychosomatic model and offered some flexibility in service delivery. Nearly all offered education including some form of activity management, supportive psychological therapy, and tried to overcome resource limitations by referring to other services. However, the detail of what was offered, how it is implemented, and its effectiveness remains unclear.

Future clinical research into the management of ME/CFS needs to move beyond describing patients’ needs and experiences, and the barriers and facilitators of changing practice, both of which are now well-established, to focus on developing and evaluating ways to improve care.

This should include an evaluation of specialist ME/CFS service provision across the UK, including a gap analysis, audit against the recommendations in the 2021 NICE Guideline^11^, and service outcomes. This could be enabled by publication of a national service specification promised as part of the UK Government’s 2025 Final Delivery Plan on ME/CFS^18^, which is reported to have been developed but no publication date has been specified.

The limitations of this study lie in the representativeness of the participants. The sample may not represent all people with ME/CFS. Participants are broadly similar to other studies examining people with ME/CFS’ needs^14^ and large ME/CFS surveys^19,20^, but specialist service users tend to be younger and to have shorter lived experience of the condition than respondents recruited through ME/CFS organisations^21^. They may therefore need more support to understand and manage their illness, although studies of specialist service users report broadly similar needs^22,23^. A further possible limitation may be that, in their feedback, participants often discussed healthcare in general rather than specialist ME/CFS services, possibly because few had been able to access specialist care. However, studies focussing on specialist services suggest that the differences in reported needs are small.^22,23^ Finally, participants reported having been diagnosed with ME/CFS. We did not confirm these diagnoses against clinical criteria or health records, given the documented inaccuracies, omissions and inconsistencies in ME/CFS recording across primary and secondary care^24,25^. Some participants may therefore be found to be misdiagnosed. if thoroughly assessed or accurately recorded.

## Conclusions

People with ME/CFS need to be taken seriously by ‘ME-informed’ professionals who provide flexible, ‘joined-up’ care. This involves long-term support, advocacy and practical help to address activity and participation limitations, self-management, active management of co-morbidities and symptoms, and support to address social isolation and interactions with other people. Further research is urgently required to evaluate ME/CFS services across the UK to establish adherence to the 2021 NICE Guidance^11^, efficacy and identify best practice.

## Data Availability

All data produced in the present study are available upon reasonable request to the authors

## Data Availability Statement

The dataset generated during this study is available from the corresponding author upon reasonable request.

## Acknowledgments

The authors thank the advisory groups’ members for their unstinting support throughout the project. We also acknowledge the valued contribution of the late Dr Peter Gladwell whose wise counsel contributed to the funding, conception and data collection of this project. He preferred not to appear as an author posthumously.

## Biographical details

Prof Tyson is emerita Professor of Rehabilitation, University of Manchester. She lives with ME.

Mr Fleming is the research manager at the ME Association, UK. He lives with ME.

