## Supplemental File 1 for "The Clinical Needs of People with Myalgic Encephalomyelitis/ Chronic Fatigue Syndrome; Results of a Mixed Methods Survey"

**Supplementary File 1. Ways to reduce the demands of attending a service.**

**Duration of appointment**. Appointments, even when attended remotely can be exhausting. Recommended ways to minimise this were to:

- Minimise waiting times and ensure appointments started promptly, or communicate delays in advance.
- Offer short appointments, with the option to split longer assessments or discussions across multiple sessions.
- If (relatively) long appointments were unavoidable, to allow breaks during appointments, and between assessments, tests or procedures.

**Cognitive demands and communication:** Respondents described difficulty answering unexpected questions, processing information, completing forms and remembering clinical advice. Thus, commonly requested accommodations included, to:

- Provide key information, decisions, recommendations and follow-up instructions in writing. This may be in addition to verbal interactions.
- Send information, questionnaires, forms, relevant information etc in advance, so patients could process the information, formulate answers, and where necessary, complete them in their own time.
- Accept pre-prepared written statements or summaries of symptoms and concerns to reduce the demands of assessment.
- Allow extra time for to patients process questions and formulate answers without being rushed or interrupted. Use clear, straightforward language and check understanding throughout consultations. Also, allow patients to record appointments so they can revisit information and decisions later.
- Provide reminders of appointments and avoid last-minute changes.

**Travel and mobility:** Participants consistently raised how travel and navigating unfamiliar environments consume physical and cognitive energy and greatly add to the demands of attending a service. These could be minimised by:

- Maximising the accessibility of the premises by:
  - minimising travel demands as far as possible (e.g. close to public transport, disabled parking facilities, and the entrance of the premises).
  - Using accessible buildings (e.g. step-free routes, wheelchair access, and accessible toilets)/
  - Providing clear information regarding travel and walking distances, assistance available, availability of wheelchairs/scooters, public transport, parking facilities, building access and facilities.

**The environment:** Although not everyone was affected, many participants described how the environment could add to the challenges of attending a service and made it impossible for some. Common The following accommodations were highlighted:

- Provide a quiet place to rest before and/or after, and occasionally during consultations. This should include reclining seating/ beds for those with orthostatic intolerance
- Minimise the sensory demands by having quiet waiting and consulting rooms, adjustable lighting levels, and fragrance-free environments (and individuals).
